# A hierarchical generative model of healthy cell states identifies candidate therapeutics in aortic dissection

**DOI:** 10.64898/2026.12.16.26370613

**Authors:** Genmao Cao, Runye Shi, Hanji Fang, Zhiqin Chen, Yubin Hu, Weiguo Fu, Xiaolei Lin, Jianfeng Feng, Lixin Wang

## Abstract

Aortic dissection (AD) is a severe vascular disease involving complex changes in vascular and immune cell states, yet pharmacological strategies targeting the underlying pathology remain limited. Although single-cell transcriptomics enables cell-type-specific characterization of these changes, translating disease-associated signatures to prioritize drugs with the potential to reverse multicellular dysregulation remains challenging. Here we collected 423,126 human aortic cells from 26 individuals with AD and 23 controls, and defined 61 control-derived healthy-reference subtype states across 11 major cell types using a hierarchical mixture-of-experts variational autoencoder. Twelve states showed significantly higher reconstruction errors in AD, with notable deviations observed in specific fibroblast, endothelial and smooth muscle cell populations. These disease-associated abnormalities were accompanied by convergent transcriptional alterations involving extracellular-matrix remodeling and immune responses, informing the prioritization of potential candidate compounds. Top-ranked candidates were subsequently evaluated in a β-aminopropionitrile-induced mouse model of AD. Treatment with GSK-429286A, PD-0325901 and tanespimycin were found to attenuate aortic dilatation, with the latter two also improving survival and reducing elastin degradation. Together, these findings establish a healthy-reference framework linking disease-associated cellular deviations to multicellular drug prioritization and identify potential therapeutic candidates for AD with supporting preclinical evidence.

## Introduction

Aortic dissection (AD) is a life-threatening vascular disease characterized by separation of the aortic wall layers, which is associated with high morbidity and mortality^1^. Current management of AD relies on haemodynamic control, with surgical or endovascular repair when indicated^2^. Although these invasive procedures may carry procedural risks and substantial economic burdens^2,3^, effective pharmacological therapies targeting the pathological processes underlying aortic wall degeneration remain limited^4^. Given that aortic wall integrity depends on complex interactions among vascular, stromal and immune cells^5^, the identification of candidate drugs may benefit from integrating evidence of altered biological processes across multiple cell types.

Single-cell RNA sequencing (scRNA-seq) has emerged as a powerful tool for dissecting the cellular heterogeneity and related molecular mechanisms in AD. Previous studies using this approach have identified AD-associated alterations in smooth muscle cell (SMC) states and inflammatory responses in macrophages and neutrophils^6-8^. While conventional analyses focused on changes in cell abundance or individual molecular features^9^, they do not directly quantify the overall extent of disease-associated transcriptional perturbation across cell states. Such perturbations can be substantial even when cell abundance remains relatively stable^10^. Moreover, comparisons at the level of major cell types may obscure abnormalities restricted to specific states or conflate compositional and transcriptional changes. Separate lists of differentially expressed genes (DEGs) also could not directly establish priorities among affected states across cell types. Therefore, quantifying cell-state deviations from a control reference could help identify the states most transcriptionally perturbed in AD. These deviations could then guide the integration of transcriptional signatures across cell types to prioritize candidate drugs targeting multicellular disease processes.

Recent reference-based approaches, such as scPSS and AnnQ, quantify cellular abnormalities using either distances to healthy neighbours in principal-component space or deviations in cell-type annotation uncertainty from a control baseline^11,12^. However, unresolved heterogeneity within major cell lineages necessitates explicit consideration of diverse cellular states when constructing reference distributions^13^. For example, studies of SMC phenotypic switching in atherosclerosis have identified contractile, collagen-producing and immune-associated states within the same lineage^14,15^. Such diversity highlights the importance of capturing state-specific baseline variation in healthy references to distinguish disease-associated transcriptional deviations from normal cell-state differences.

To address this challenge, we developed a hierarchical mixture-of-experts variational autoencoder (MoE-VAE) to construct a control-derived reference that represents cellular heterogeneity within major aortic cell types and mapped AD cells onto this reference using fixed expert networks. This model was applied to integrated single-cell transcriptomes from 423,126 human aortic cells across 49 individuals, comprising 26 individuals with AD and 23 non-aneurysmal or healthy controls. State-specific case-control differences in reconstruction error were used to quantify deviations from the control reference and to weight the integration of subject-level differential-expression evidence across subtypes and major cell types. By comparing disease signatures with drug perturbation profiles, we prioritized compounds predicted to reverse these expression patterns across multiple cell types. Selected candidates were subsequently evaluated in a mouse model of AD to validate their effects on aortic pathology and survival.

## Results

### MoE-VAE model defines 61 reference cell states in the human aorta

We integrated 423,126 aortic cells from 49 individuals across seven data sources, comprising six public GEO datasets and one institutional cohort. The integrated dataset comprised 210,185 cells from 26 individuals with AD and 212,941 cells from 23 non-aneurysmal or healthy control (Fig. 1A and Fig. S1A-B). Original major-cell-type annotations were available for 245,053 cells (Fig. S1C). To account for the sparsity and technical heterogeneity of single-cell transcriptomic data, we used the single-cell foundation model CellFM to derive cell embeddings. The resulting embeddings were further corrected for source-associated batch effects using AIF before being used as input to the MoE-VAE (Fig. 1B and Fig. S2A-D). This preprocessing reduced source-associated structure while largely preserving local major-cell-type organization, as evidenced by increased source-neighbour entropy (0.386 to 0.517), a decreased proportion of same-source neighbours (0.684 to 0.561), and minimal changes in cell-type neighbourhood consistency (0.754 to 0.746) (Fig. S2E).

**Fig. 1.**
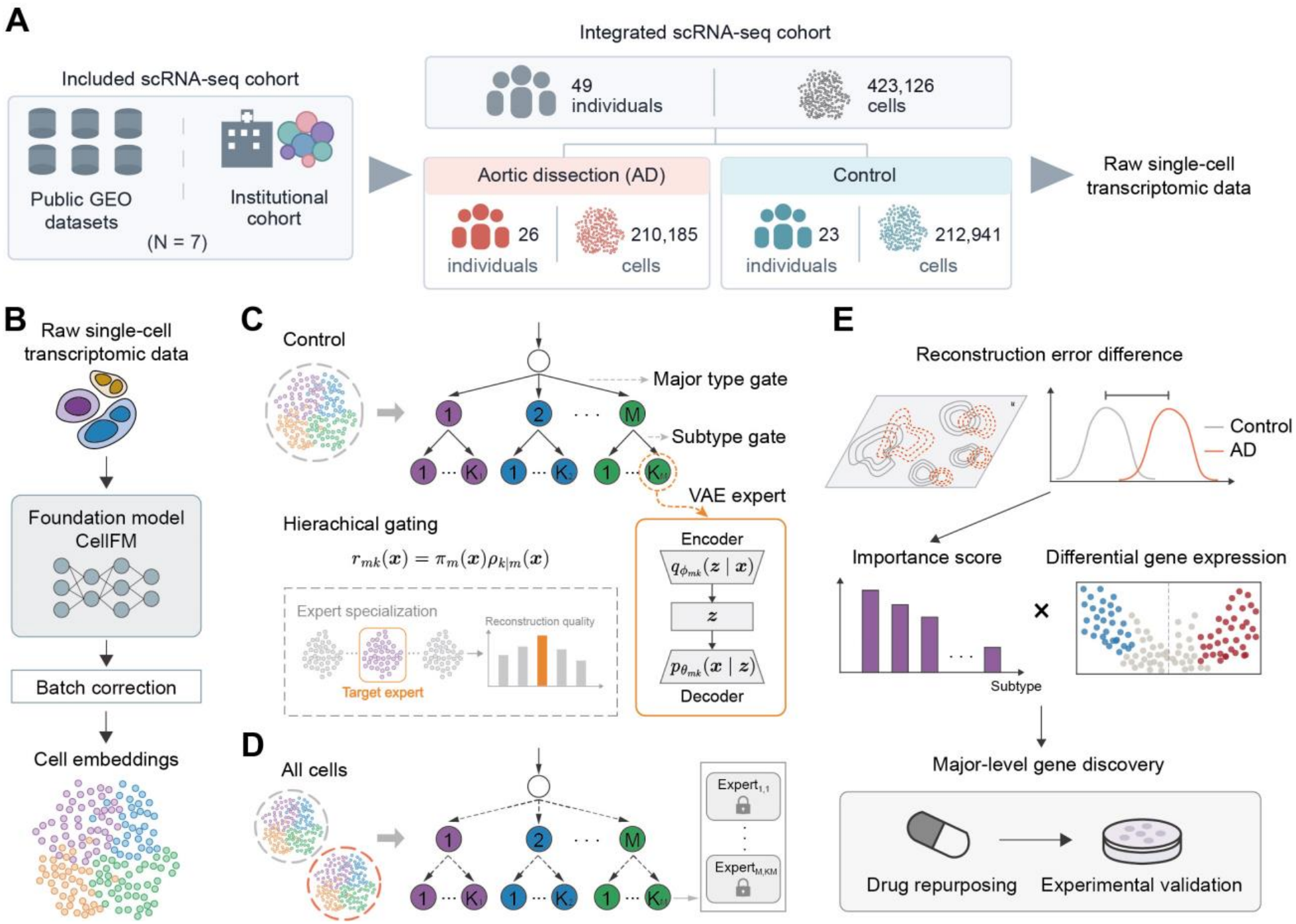
Study design and hierarchical generative modelling framework for aortic dissection. **(A)** Integrated single-cell cohort for model training, validation and candidate therapeutic target discovery, comprising 423,126 aortic cells from 26 individuals with aortic dissection (AD) and 23 controls across six public GEO datasets and one institutional cohort. **(B)** CellFM encodes single-cell transcriptomes into cell embeddings, which are corrected for source-associated batch effects using adversarial information factorization (AIF). **(C**) Stage 1 jointly trains hierarchical gates and VAE experts using control cells to establish a healthy reference. The gates estimate assignment probabilities for major cell types and their subtypes, while the experts learn to reconstruct cell embeddings for the corresponding healthy states. (**D**) In Stage 2, all expert parameters are frozen, and only the hierarchical gating networks are re-optimized using AD and control cells to map both groups onto the fixed healthy reference. (**E**) Frozen VAE experts reconstruct cell embeddings, and the differences between input and reconstructed embeddings define reconstruction errors. Subtype importance is calculated as the assignment-weighted AD-control difference in mean reconstruction error, normalized to the control mean. These scores weight differential-expression evidence to identify disease-associated genes within each major cell type for drug repurposing and experimental evaluation.

To reduce the influence of disease-associated transcriptional shifts on cell-state assignment, we developed a two-stage MoE-VAE that anchored both AD and control cells to a shared control-derived reference. In stage 1, the model was trained using only control cells from 20 control individuals, with 3 additional controls held out for validation (Table S1). Over-clustering across 11 major cell types initialized 110 candidate experts, of which 61 were retained after excluding states with insufficient assignment mass or cross-subject support (Fig. 1C and Fig. S3). Each expert represented a reference cell state within a major lineage. In the validation set, the model achieved 94.0% accuracy in major classification and a reconstruction mean squared error of 9.0×10^−4^ in the standardized CellFM-AIF space, while the target expert achieved the lowest reconstruction error for 89.4% of 17,808 eligible cell.

In Stage 2, the expert networks were frozen while the hierarchical gating networks were refined using both AD and control cells, allowing both groups to be mapped onto the same 61 control-derived reference states without introducing disease-specific experts (Fig. 1D). Marginal alignment and control-cell distillation were used to constrain changes in cell-state assignments (Fig. S4A). The median total variation in expert-assignment probabilities between stages was 0.051 in controls and 0.251 in AD, with the most probable expert changing for 5.1% and 40.8% of cells respectively. These findings were consistent with largely stable control-cell assignments alongside greater redistribution of AD cells across the shared reference states (Fig. S4B-C). The proportion of AD cells also varied across reference states when quantified using either top-expert assignments or soft assignment mass (Fig. S4D). The major cell-type classification accuracy was 90.3% across 39,736 annotated cells from 7 held-out participants.

Disease-associated cell-state deviations were then quantified by comparing assignment-weighted reconstruction errors between AD and control cells within each reference state, accounting for within-subject correlation (Fig. 1E). The resulting disease-deviation scores were used to weight differential-expression evidence for gene prioritization, informing subsequent drug candidate identification and in vivo validation.

### AD-associated deviations are concentrated in specific vascular and immune cell states

The 61 healthy-reference cell states varied in cellular abundance across the 11 major cell types (Fig. 2A), with their relative proportions also differing between AD and control samples (Fig. 2B). Each cell state was characterized by a distinct gene-expression profile identified through comparison with all other states within the same major cell type (Table S2). In a shared t-SNE space, two groups exhibited broadly similar global distributions (Fig. 2C-D), consistent with their mapping to the same reference states. Nevertheless, there were subtle differences in cell distributions within specific lineages, for example, SMCs. To quantify disease-associated deviations beyond these distributional differences, we compared reconstruction errors between AD and controls within each reference state. We found that 12 of the 61 subtypes showed significantly higher reconstruction error in AD (one-sided FDR < 0.05; Fig. 2E) (Table S3), indicating that disease-associated deviations were concentrated in a subset of cell states.

**Fig. 2.**
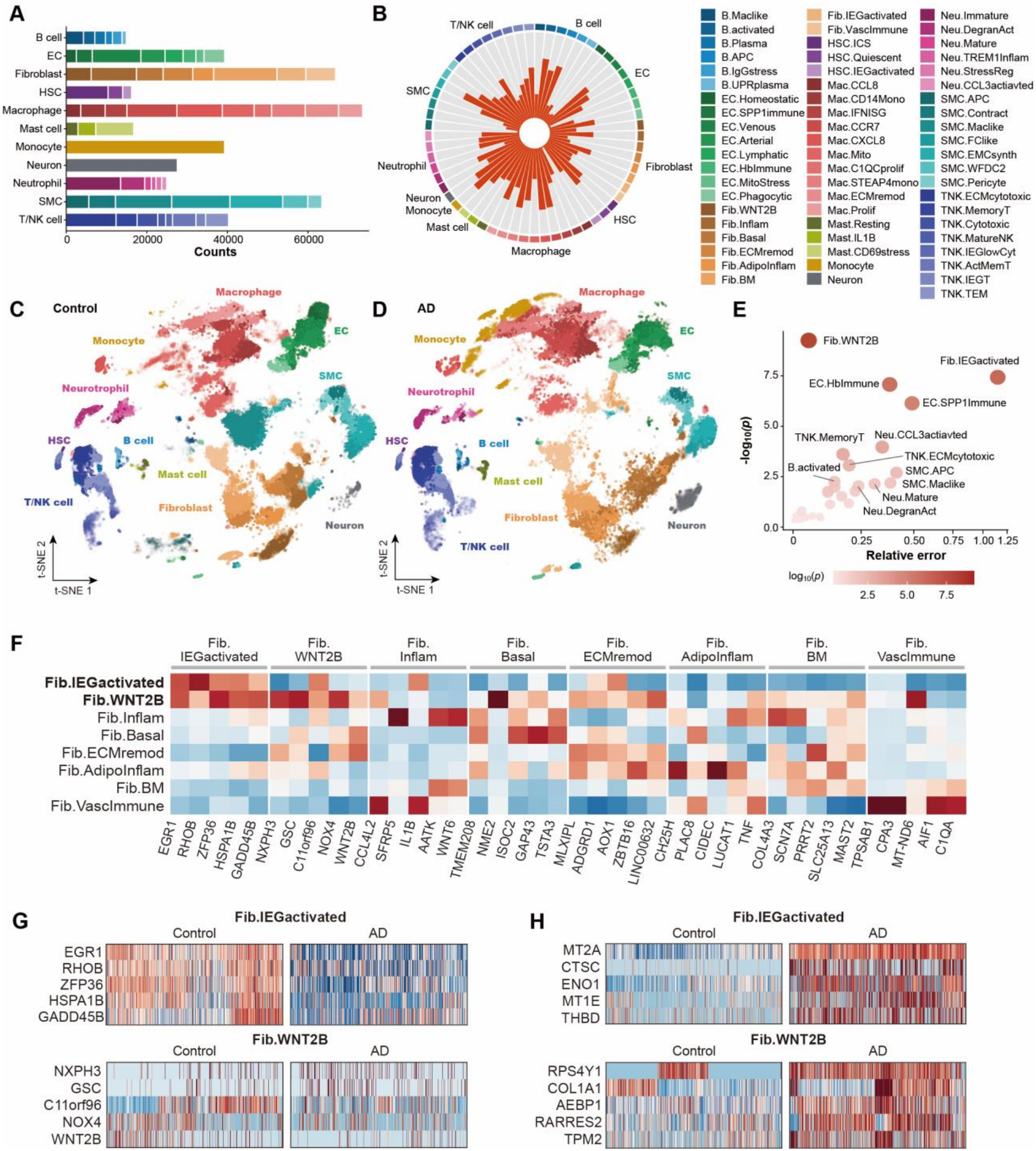
Healthy-reference modelling identifies subtype-specific abnormalities in AD. **(A)** Assignment-weighted abundances of 61 healthy-reference cell states across 11 major cell types. Each cell state is modelled by one VAE expert. **(B)** AD (orange) and control (grey) contributions to the total assignment mass of each subtype. The outer ring indicates subtype identity. **(C**-**D)** Shared t-SNE embedding of CellFM-AIF representations, showing control (**C**) and AD (**D**) cells colored by reference subtype. **(E)** Subtype-level relative reconstruction error versus −log_10_(*P*). Relative error is the AD–control difference in assignment-weighted mean reconstruction error divided by the control mean. Only positive relative errors are shown. Labels identify selected subtypes with BH-FDR < 0.05. *P* values were obtained from one-sided weighted linear models with subject-clustered standard errors, with a subject-level Welch fallback. **(F)** Expression of five characteristic genes identified in control cells for each fibroblast healthy-reference expert. Rows represent expert-defined cell states, and columns are grouped by the expert from which the genes were selected. **(G)** Expression of characteristic genes in cells assigned to the Fib.IEGactivated and Fib.WNT2B healthy-reference experts, shown separately for controls and AD. **(H)** Expression of candidate genes contributing to reconstruction error in the Fib.IEGactivated and Fib.WNT2B experts, shown separately for controls and AD.

The largest deviation was observed in the immediate-early gene (IEG) activated fibraoblast state (Fib.IEGactivated), with a 114.7% increase in reconstruction error (95% CI, 72.9-156.4%), compared with a modest 5.4% increase (95%CI, 3.707.2%) in the WNT2B-expressing fibroblast state (Fib.WNT2B) (Fig. S5). Other prominent deviations involved *SPP1*-associated immune-like endothelial cells (EC.SPP1Immune) and antigen-presenting (SMC.APC) and macrophage-like SMC states (SMC.Maclike), whereas smaller but significant increases were detected in several neutrophil, T/NK and B-cell states (Fig. 2E and Fig. S5-S6). Across all the cell subtype states, differences in pooled assignment proportions between AD and controls were inversely correlated with relative reconstruction deviations (Pearson *r*=-0.48; Fig. S7A). Donor-level weighted reconstruction errors for representative fibroblast, SMC and endothelial states are shown in Fig. S7B.

We next examined whether changes in state-specific marker expression were associated with reconstruction-error deviations, focusing on the states with elevated reconstruction errors identified above (Fig. 2F and Fig. S8), IEG-activated fibroblasts exhibited more pronounced expression differences than WNT2B-expressing fibroblasts (Fig. 2G). IEG-activated fibroblasts exhibited more pronounced expression differences than WNT2B-expressing fibroblasts (Fig. 2G). Altered expression was also observed in other states, including reduced *CCL3* and *MSR1* expression in antigen-presentation-associated SMCs and reduced *APOC1* and *APOE* expression in *SPP1*-associated ECs in AD (Fig. S9). We further identified the genes contributing most to the elevated reconstruction errors, which consistently showed higher expression in AD cells compared with controls across fibroblast, SMC, endothelial and T/NK-cell states of interest (Fig. 2H and Fig. S10).

### Transcriptional changes across cell states converge on ECM-remodeling and immune responses

We mapped the state-level disease-deviation scores to each major cell type and found the largest overall deviation in SMCs (18.7%, corrected *P* = 0.00985), followed by ECs (16.5%, corrected *P* = 5.72×10^−6^), fibroblasts (11.3%, corrected *P* = 0.0159) and T/NK cells (10.3%, corrected *P* = 2.30×10^−4^) (Fig. 3A and Table S4). Fig. 3B shows the distribution of AD cells with reconstruction errors exceeding the 75th percentile of controls within the same major cell type, revealing their concentration in specific regions of the corresponding major type.

**Fig. 3.**
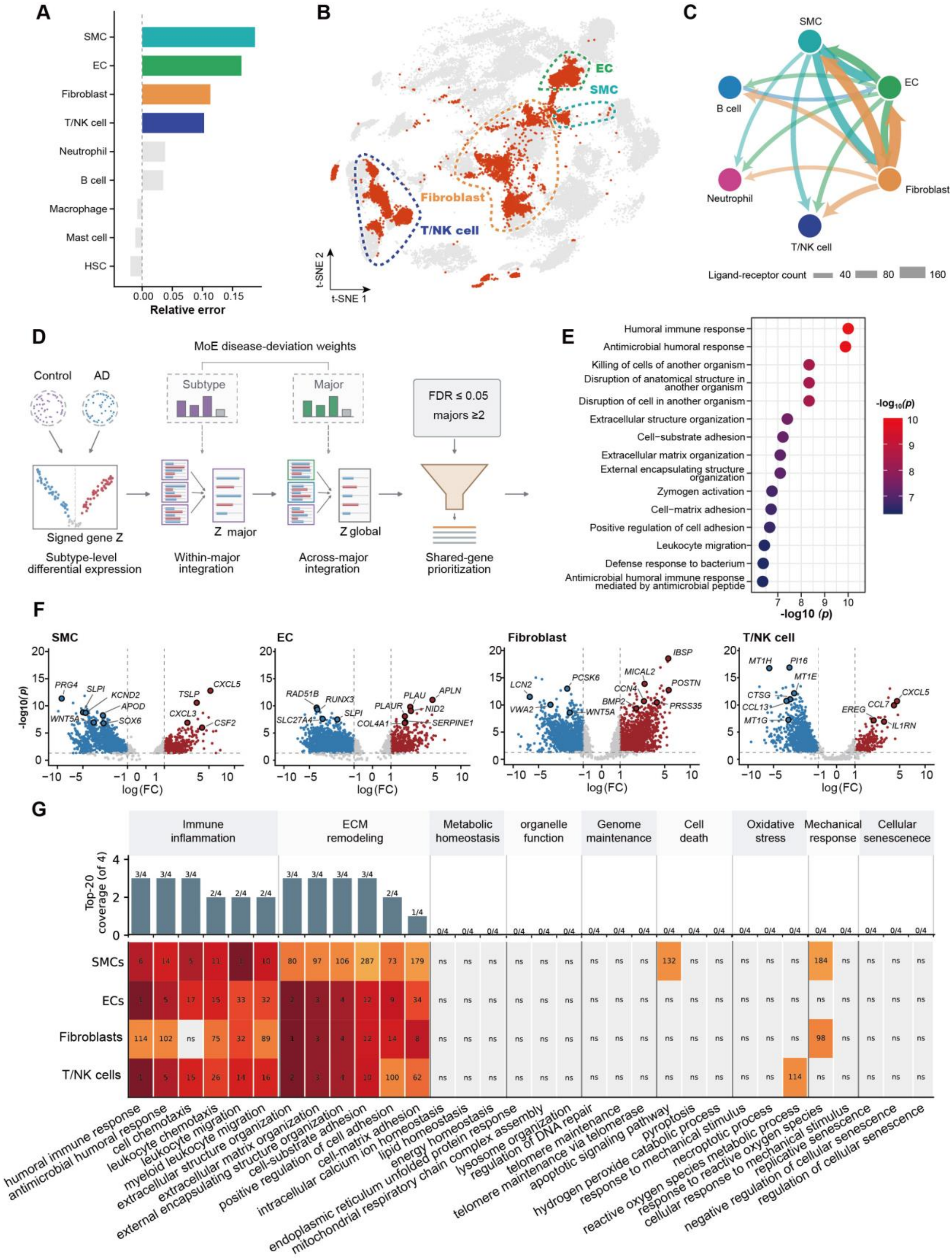
Cell-state deviations converge on vascular remodeling and inflammatory programs in AD. **(A)** Major-cell-type relative reconstruction-error differences between AD and controls. Colored bars indicate FDR < 0.05. Major-level significance was assessed by weighted Stouffer combination of state-level one-sided tests, followed by BH-FDR multiple correction. (**B**) AD cells with reconstruction errors exceeding the 75th percentile of the corresponding control major cell type (red), overlaid on control cells (grey) in the shared t-SNE space. Dashed outlines highlight the four prioritized major cell types. (**C)** CellChat-derived, differential-expression-linked ligand-receptor network. (**D**) Gene-prioritization workflow. Signed differential-expression evidence from expert-defined subtype states is combined within major cell types and then across majors using MoE disease-deviation weights. Shared genes are retained at FDR < 0.05 with support from at least two majors. (**E**) GO-BP enrichment of shared AD-associated genes selected by absolute global Z scores. (**F**) Aggregated differential-expression evidence in SMCs, ECs, fibroblasts and T/NK cells. Each point represents a gene supported by differential-expression evidence from at least two expert-defined cell states within the same major cell type. (**G**) Comparative GO-BP enrichment across SMCs, ECs, fibroblasts and T/NK cells highlights convergence on immune-inflammatory and extracellular matrix (ECM) remodeling programs.

To investigate the transcriptional changes associated with AD, we performed subject-level pseudobulk differential expression gene (DEG) analysis. Of 52,130 significant state-gene pairs, 36,705 met additional criteria for effect size, expression prevalence and directional concordance. We then performed CellChat-based ligand-receptor analysis among the six major cell types with positive disease-deviation scores (Fig. 3C, Fig. S11 and Table S5), keeping interactions involving differentially expressed ligand or receptor subunits in the corresponding sender or receiver cell type. A total of 1,172 interactions were identified across 30 directed cell-type pairs, with 987 found among the 15 pairs with the highest interaction counts (Fig. S12A-B). Among these 15 pairs, extensive bidirectional interactions were identified among fibroblasts, SMCs and ECs, whereas T/NK cells only acted as receivers of signals from these three cell types (Fig. S12A).

We further integrated differential-expression evidence using disease-deviation weights within and across major cell types, identifying a total of 6,586 shared significant genes supported by at least two major cell types (Fig. 3D) (Table S6). Gene Ontology (GO) enrichment analysis of these shared genes predominantly highlighted processes related to extracellular matrix (ECM) organization and adhesion, as well as immune responses (Fig. 3E and Fig. S13) (Table S7). Beyond these shared biological processes, genes supported by at least two subtypes within the same major cell type revealed major-level transcriptional alterations (Fig. 3F). While we found increased expressions of *CXCL5, CXCL3, TSLP* and *CSF2* in SMCs consistent with inflammatory activation, ECs exhibited increased *APLN, PLAU, PLAUR, SERPINE1, NID2* and *COL4A1* expressions, focusing more on the vascular and ECM-associated responses. Fibroblasts showed increased *POSTN, IBSP, PRSS35* and *CCN4*, and T/NK cells displayed increased *CXCL5, CCL7, IL1RN* and *EREG* alongside reduced metallothionein family expression. alongside reduced metallothionein-family expression. Despite these cell-type-specific differences, immune-inflammatory and ECM-related processes consistently ranked among the leading enriched pathways across all four cell types, whereas cell-death and oxidative-stress processes were less prominent (Fig. 3G). These convergent transcriptional programs provided a disease-informed basis for subsequent drug prioritization.

### Predicted reversal of multicellular AD transcriptional signatures prioritizes candidate drugs

To identify drugs capable of reversing AD-associated transcriptional alterations, we integrated disease signatures from individual major cell types with LINCS drug-response profiles. Compounds were ranked by a composite score that prioritized the breadth of predicted reversal across major cell types (Table S8). Among 320 compounds, 294 showed predicted reversal in one major cell type and 24 in two, whereas only entinostat and PD-0325901 showed reversal across three. Entinostat was ranked first with predicted reversal in SMCs, ECs and fibroblasts, followed by PD-0325901 with support from SMCs, fibroblasts and T/NK cells. Although dimethyl fumarate achieved the highest global reversal Z score (*Z* = 10.82), its effect was restricted to T/NK cells, placing it fourth in the composite ranking. (Fig. 4A). Meanwhile, tanespimycin and GSK-429286A ranked third and fifth respectively

**Fig. 4.**
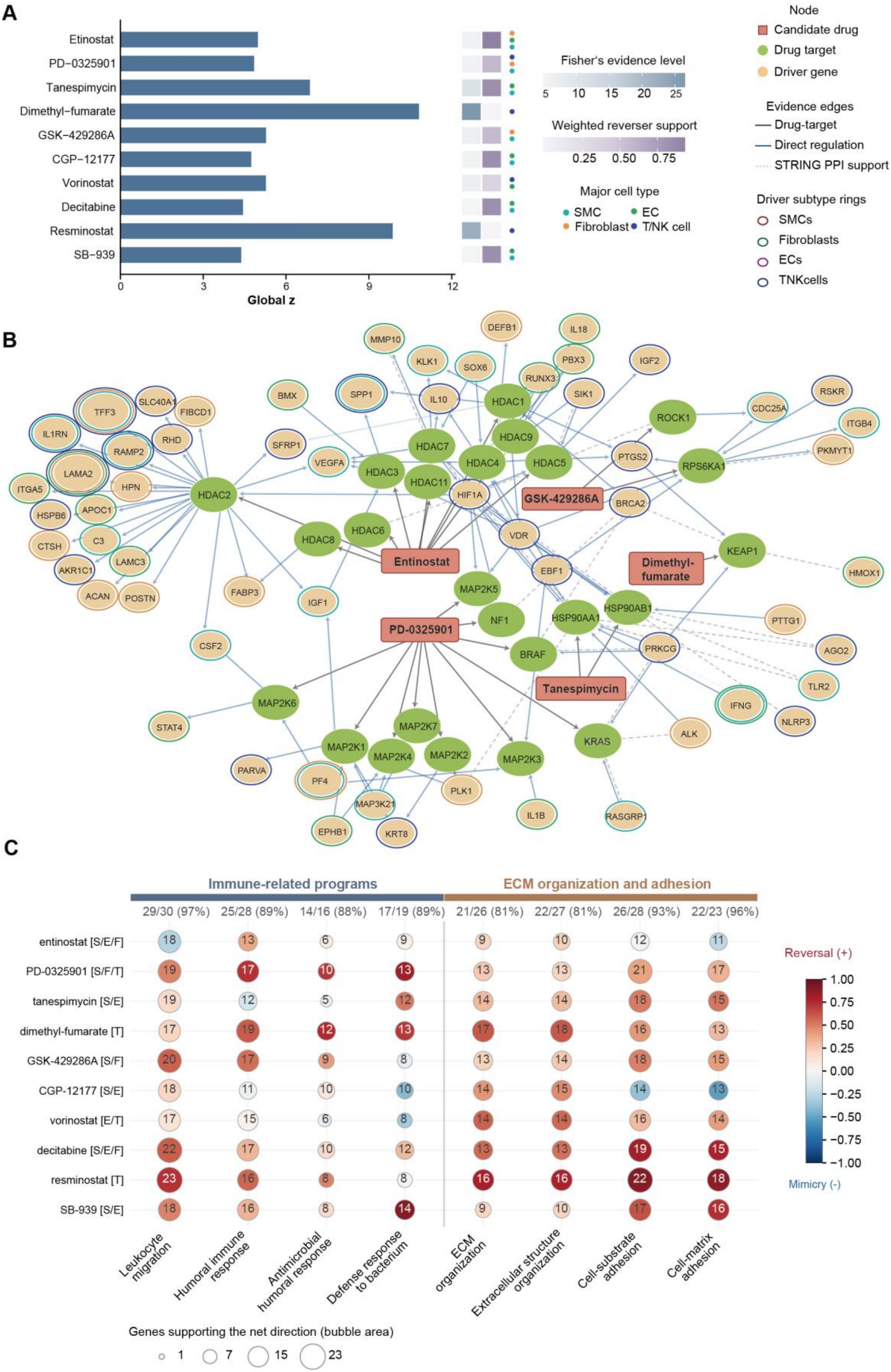
Candidate drugs predicted to reverse multicellular disease programs in AD. **(A**) Top ten candidate drugs ordered by the composite multicellular score. Bars show global reversal Z scores obtained by disease-deviation-weighted integration across major cell types. Annotation tiles indicate global reversal significance and disease-weighted support from reversing major cell types. (**B**) Candidate drugs are predicted to perturb AD-associated programs across major cell types through HDAC-, MAPK-, HSP90-, ROCK- and KEAP1-associated mechanisms. (**C**) Most top 10 candidate drugs are predicted to reverse disease-associated transcriptional changes in immune-related and ECM remodeling programs.

To investigate the potential molecular mechanisms underlying these prioritized drugs, a drug-target-gene network was constructed for the five highest-ranked compounds (Fig. 4B). Within this network, entinostat was associated with histone deacetylase (HDAC) targets and PD-0325901 with mitogen-activated protein kinase (MAPK) signaling pathway. In addition, tanespimycin showed connections to HSP90, whereas GSK-429286A and dimethyl fumarate were linked to ROCK and *KEAP1* respectively. Collectively, 25 drug-associated targets were connected to 60 AD-related genes across SMCs, ECs, fibroblasts and T/NK cells, suggesting distinct molecular routes through which these compounds might modulate disease-associated transcriptional alterations.

We next assessed predicted drug reversal across eight predefined immune- and ECM/adhesion-related gene signatures, with net reversal signals observed in 67 of the 80 drug-signature combinations (Fig. 4C). Simulated drug perturbations were further evaluated using the frozen healthy-reference model across eight selected states (Fig. S14A) and four major cell types (Fig. S14B), where reconstruction errors were consistently lower than those observed in the corresponding baseline AD profiles.

### In vivo validation supports therapeutic potential of candidate compounds

In-vivo experiments were conducted to test the therapeutic potential of the top 5 predicted candidates. As therapeutic benefits of entinostat and dimethyl-fumarate have been verified in the previsou reports^16,17^, we only selected PD-0325901, GSK-429286A, and tanespimycin for in a mouse model of AD. Three-week-old C57/BL6 male mice received oral 0.5% β-aminopropionitrile (BAPN) from day 0, followed by vehicle or one of the three drugs every other day beginning on day 14, with 15 mice per group (Fig. 5A). Over the 28-day experiment, PD-0325901 and tanespimycin were associated with improved survival compared with vehicle, whereas no significant survival difference was observed with GSK-429286A (Fig. 5B). All the three drugs reduced maximum aortic diameter (Fig. 5C), indicating less aortic dilatation. Gross aortic specimens and histological sections were examined to assess changes in aortic wall structure (Fig. 5D). Elastin degradation grades were lower after PD-0325901 or tanespimycin treatment, but not significantly different after GSK-429286A treatment. Neither significant changes in medial thickness nor collagen area were detected (Fig. S15).

**Fig. 5.**
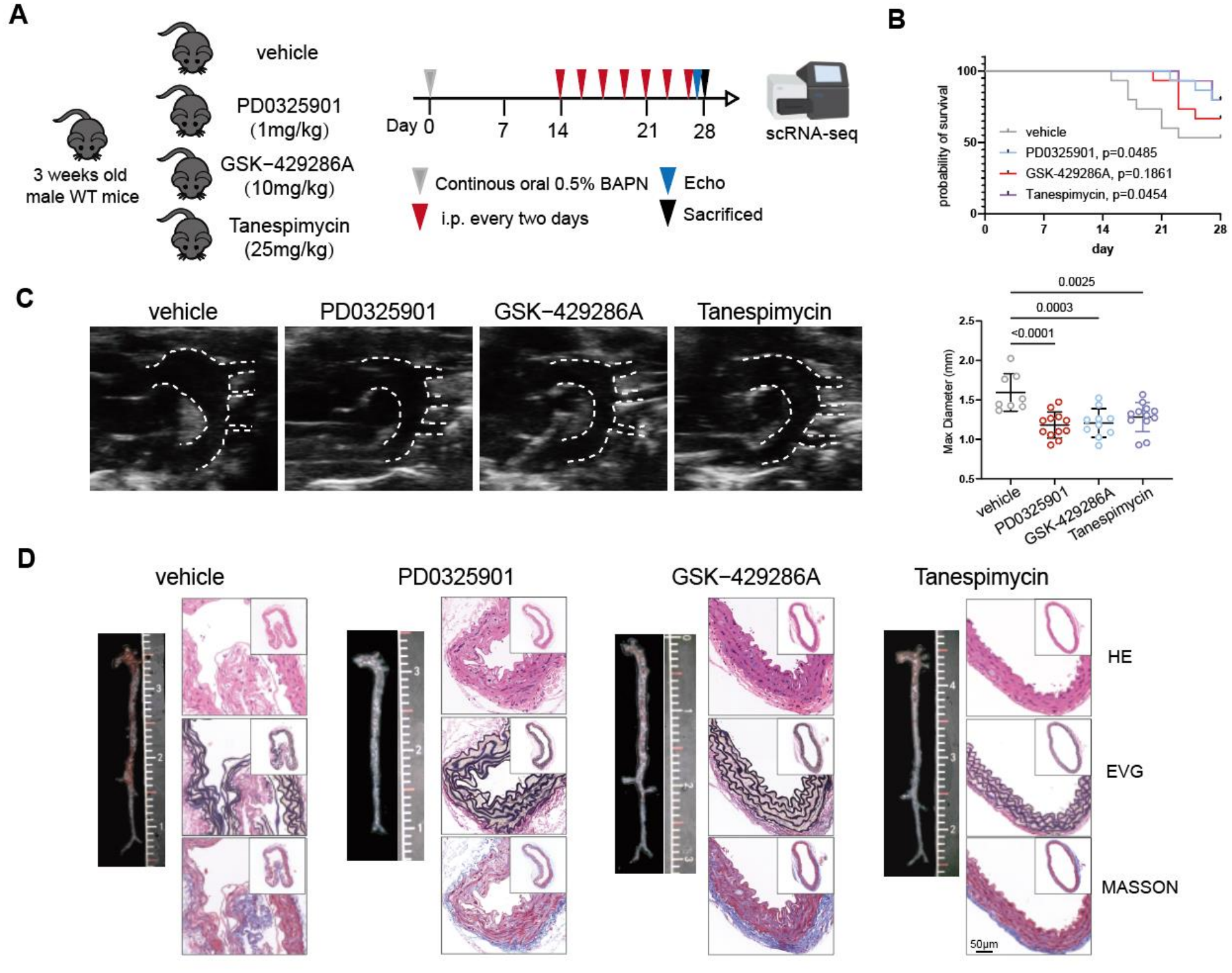
In vivo evaluation of candidate drugs in BAPN-induced AD. **(A**) Experimental design. Three-week-old male C57BL6 mice received continuous oral 0.5% β-aminopropionitrile (BAPN) from day 0. Vehicle, PD-0325901 (1 mg kg^−1^), GSK-429286A (10 mg kg^−1^) or tanespimycin (25 mg kg^−1^) (*n* = 15 per group) was administered intraperitoneally every other day from day 14. (**B**) Kaplan-Meier survival curves during the 28-day experiment. *P* values indicate comparisons with vehicle using the Gehan-Breslow-Wilcoxon test. (**C**) Representative echocardiographic images and maximum aortic diameter across treatment groups. Dashed lines outline the aorta. Group differences were assessed by ANOVA. *P* values indicate comparisons with vehicle. (**D**) Representative gross aortic specimens and histological sections showing aortic wall morphology, elastic fibres and collagen deposition, assessed by haematoxylin and eosin (H&E), elastic van Gieson (EVG) and Masson’s trichrome staining, respectively. Insets show lower-magnification views.

To determine whether these therapeutic effects were accompanied by reversal of human AD-associated transcriptional alterations, we performed scRNA-seq of mouse aortas. Cell-level evidence of an AD-opposing expression shift was detected in 5 of 7 comparisons, including PD-0325901 in SMCs and fibroblasts, tanespimycin in SMCs and ECs, and GSK-429286A in fibroblasts (Fig. 6A and Fig. S16). Leave-one-out sensitivity analyses confirmed that the AD-opposing direction was maintained in all five comparisons showing cell-level evidence of reversal. In contrast, PD-0325901 did not show reversal in T/NK cells, nor did GSK-429286A in SMCs. These responses were also reflected in the complementary AD-aligned scores, with lower values indicating expression changes opposing to the human disease signature (Fig. 6B).

**Fig. 6.**
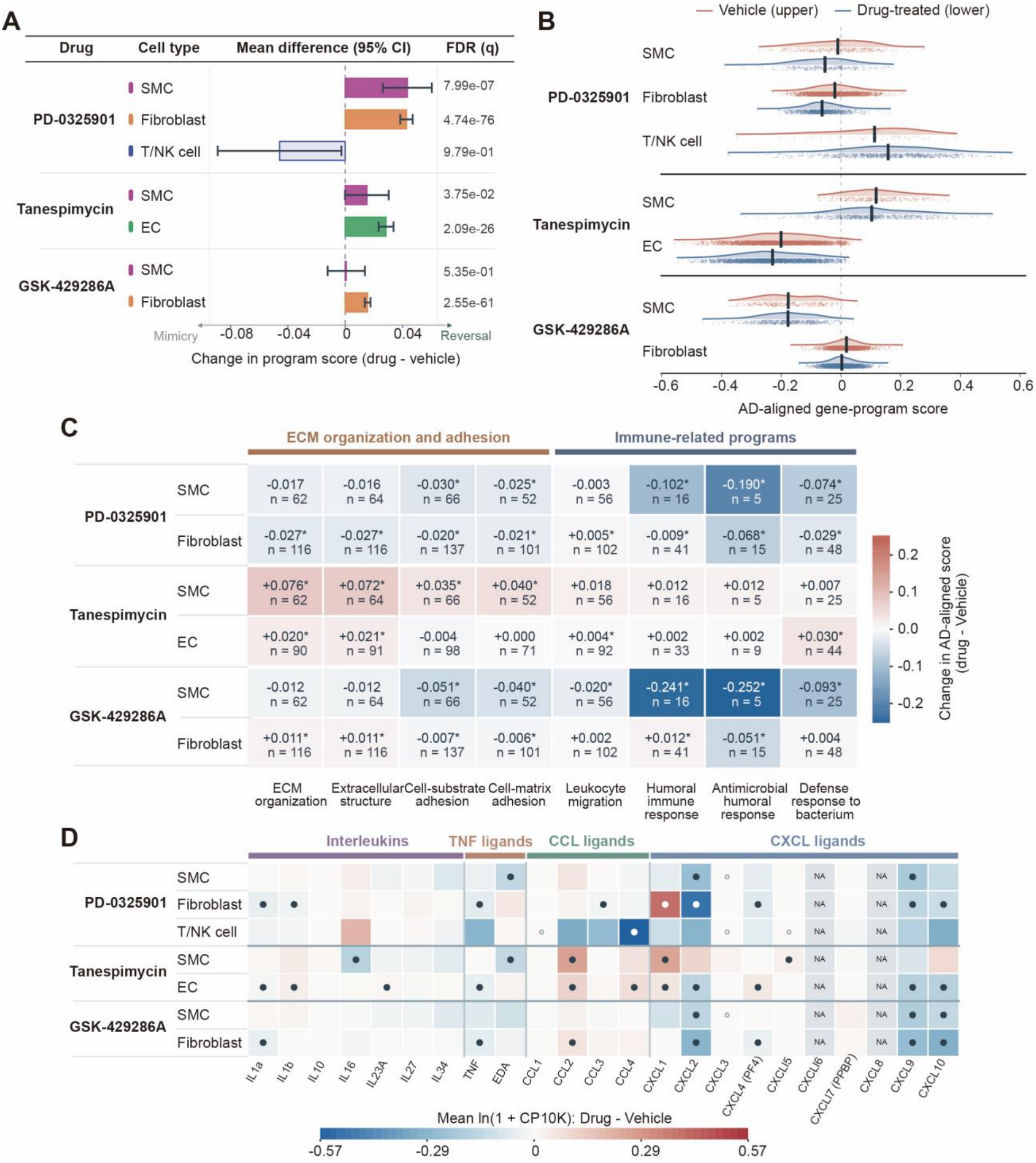
Single-cell validation of drug-induced reversal of AD-associated gene programs. (**A**) Drug-associated changes in human AD-related gene programs within selected major cell types. Programs genes were identified by intersecting human cell-type-specific AD-associated genes with drug-mechanism GO gene sets and mapping them to mouse orthologues. (**B**) Single-cell distributions of the same programs expressed as AD-aligned scores. Lower scores indicate expression changes opposing human AD. (**C**) Drug-associated changes in AD-aligned scores for ECM organization, adhesion and immune-related programs. Scores use mouse orthologues of human AD-associated genes within each GO gene set, weighted by signed human disease *Z* statistics. Asterisks indicate BH-FDR *q* < 0.05 from two-sided Welch tests. (**D**) Expression changes in selected interleukin, TNF, CCL and CXCL ligands. Filled dots indicate BH-FDR *q* < 0.05. Open circles indicate zero detection in both groups; NA denotes unavailable matrix entries.

We further assessed drug-induced changes in the previously identified immune- and ECM-related signatures. Both PD-0325901 and GSK-429286A showed reversal of these signatures in SMCs, while PD-0325901 also reversed most signatures in fibroblasts. In contrast, tanespimycin increased ECM-related scores in SMCs (Fig. 6C). Cytokine-ligand expression showed similarly heterogeneous changes (Fig. 6D). Reduced *IL1A* and *TNF* expression, together with decreases in several *CXCL*-family transcripts, was observed in fibroblasts following PD-0325901 or GSK-429286A treatment. In ECs, tanespimycin reduced *TNF, CXCL2, CXCL9* and *CXCL10* expression but increased *IL1B, CCL2* and *CXCL1*. These results implied selective modulation of inflammatory responses rather than generalized suppression of cytokine expression.

Moreover, drug treatment also reduced the expression of selected AD-associated genes identified from the human states at the gene level, including cahnges in SMCs after PD-0325901 or GSK-429286A treatment, in T/NK cells after PD-0325901 treatment, and in subsets of candidate genes in GSK-429286A-treated fibroblasts and tanespimycin-treated ECs (Fig. S17).

## Discussion

Effective pharmacological therapies targeting the underlying pathology of AD remain limited, which may be partly attributed to the difficulty of accurately identifying disease-relevant cell states using conventional single-cell analyses. Existing healthy-reference approaches offer an alternative but insufficiently account for the extensive heterogeneity within major cell types, potentially obscuring state-specific abnormalities. To address these limitations, we developed a two-stage hierarchical MoE-VAE, which enables specialized experts to learn distinct states from heterogeneous control-cell populations. Subsequently, disease and control cells are mapped onto a shared set of control-derived reference states, allowing systematic quantification of disease-associated deviations at both subtype and major cell-type levels. These deviations are then used to weight disease-associated genes across cell states, enabling the identification of drugs predicted to reverse transcriptional abnormalities across multiple cell types.

A key feature of MoE-VAE is its assessment of overall cellular deviations relative to healthy-reference states learned only from control cells. By anchoring disease-associated variation to a healthy reference, this approach captures changes in cellular states beyond differences in cell abundance or population structure^13^. This is particularly relevant in the aorta, where disease-related changes may be confined to only small subsets of cells within broader cell types. Each expert learns a distinct healthy cell state, allowing alterations restricted to specific subpopulations to be assessed without being obscured by signals from the broader cell type^18,19^. Probabilistic soft assignments across experts further accommodate cells that share features of multiple states without imposing rigid subtype boundaries. While the experts are trained exclusively on control cells and remain fixed when AD cells are mapped to the reference, elevated reconstruction errors indicate a poorer fit to the learned healthy states. Therefore, this framework complements existing approaches for characterizing altered cellular states. For instance, scPSS measures cellular deviation through distances to healthy-reference cells^11^, while AnnQ uses uncertainty in cell-type annotation to assess deviation from a reference population^12^. MrVI studies differences between samples by predicting cellular under alternative sample contexts^20^. In this context, MoE-VAE instead organizes the healthy reference into a hierarchy of states represented by VAE experts, capturing both the distribution of cells across these states and the extent to which their molecular profiles deviate from the corresponding healthy reconstructions.

Of the 61 healthy-reference experts, 12 showed significantly higher reconstruction errors in AD, with these deviations concentrated in specific cell states rather than distributed uniformly across major cell types. Previous single-cell studies have reported changes in vascular and immune cells in AD, including changes in SMCs, fibroblast-SMC interactions, and neutrophil-related inflammatory programs^7,8,21^. Our analysis further localized these alterations to distinct cellular states. This heterogeneity was particularly pronounced among fibroblasts, where reconstruction error increased by 114.7% in IEG-activated fibroblast state compared with only 5.4% in *WNT2B*-expressing fibroblast state. This marked difference may reflect the well-documented transcriptional, functional and spatial heterogeneity of vascular fibroblasts, which may render distinct fibroblast states differentially susceptible to AD^22,23^. The largest increases among ECs and SMCs were observed in *SPP1*-associated immune-like EC, antigen-presenting SMC and macrophage-like SMC states. These state-specific deviations may be triggered by exposure to environmental risk factors, immune activation in response to exogenous antigens, and interactions between immune cells and vascular wall cells. The marked heterogeneity in reconstruction deviation across states suggests that AD-associated remodeling is concentrated in specific cellular states rather than entire cell populations.

Changes in cell-state abundance did not necessarily correspond to greater deviation from the healthy reference. Across the 61 experts, changes in relative abundance showed a moderate negative correlation with reconstruction deviation, indicating that shifts in population size alone may not adequately capture the extent of cellular alterations. This distinction is conceptually important because differential-abundance methods measure whether a cell population becomes more or less common in disease^9,24^, whereas differential-state methods characterize transcriptional alterations within those populations^10^. Healthy-reference approaches 9. Healthy-reference approaches provide an additional perspective by assessing the extent to which disease cells diverge from their corresponding healthy states^13^. By jointly retaining expert occupancy and expert-conditional reconstruction deviation, MoE-VAE captures two complementary aspects of disease-associated changes, reflecting both shifts in cell-state composition and alterations in molecular profiles relative to the healthy reference.

A major biological insight from the cross-lineage analysis was that diverse cell-state deviations converged on two shared disease-associated programs, ECM remodeling and immune responses. Although SMCs, ECs, fibroblasts and T/NK-associated states exhibited distinct transcriptional alterations, their associated molecular programs consistently implicated structural remodeling of the aortic wall and inflammatory activation. This finding is consistent with previous experimental and single-cell studies of AD and related thoracic aortic diseases, which have linked changes in vascular cell states and immune activation to ECM breakdown and weakening of the aortic wall ^6,25,26^. The ligand-receptor network further suggested potential communication between vascular and immune cells, providing a possible link between ECM remodeling and inflammatory responses in AD. The predominance of T/NK cells as signal recipients may reflect their responsiveness to vascular-derived chemotactic signals, consistent with experimental evidence that endothelial cells regulate T-cell recruitment and activation through chemokine-mediated signaling^27,28^.

AD-related ECM remodeling and immune changes involved multiple cell types, suggesting that interventions targeting a single cell type may not fully address the broader spectrum of disease-associated alterations^29^. We therefore prioritized compounds predicted to reverse AD-associated transcriptional changes across multiple cell types. Our ranking emphasized the breadth of predicted reversal across cell types while also accounting for overall reversal strength, favoring candidates with consistent effects across multiple cell types over those with strong effects restricted to a single population^30,31^. Among the five top-ranked compounds, entinostat and dimethyl fumarate have previously demonstrated protective effects in mouse studies of aortic aneurysm and dissection^16,17^. We therefore evaluated the remaining three candidates in the BAPN model and found all three attenuated AD severity. These compounds target distinct molecular pathways with potential relevance to vascular remodeling. PD-0325901 is a selective MEK1/2 inhibitor that suppresses downstream ERK1/2 signaling, a pathway implicated in pathological vascular SMC phenotypic switching^32^, fibroblast activation^33^ and myofibroblast differentiation^34^. Similarly, HSP90 inhibition by tanespimycin may attenuate pathological responses in vascular SMCs and ECs, including phenotypic switching^35^, inflammatory activation^36^, and endothelial injury^37^. Beyond these cellular responses, GSK-429286A selectively inhibits ROCK1/2 and may modulate cytoskeletal dynamics regulated by RhoA and ROCK signalling. The potential relevance of ROCK inhibition is further supported by previous findings that fasudil, another ROCK inhibitor, attenuates abdominal aortic aneurysm formation by reducing apoptosis and extracellular matrix proteolysis^38^. The remaining two top-five candidates,

There remained several limitations. First, the optimal doses and treatment schedules of candidate drugs should be explored in more experiments. Further studies should evaluate a range of doses, treatment durations and starting times to, treatment durations and initiation times to assess the durability of therapeutic effects. Second, larger single-cell cohorts encompassing more individuals and a broader spectrum of disease stages are needed to validate the identified cell states and assess the robustness of the predicted treatment responses. Third, therapeutic benefits were evaluated in a BAPN-induced experimental model, which does not fully recapitulate the complexity of human AD. Further validation in independent preclinical models, including appropriate large-animal models, together with comprehensive safety assessments, will be important before clinical translation.

In summary, MoE-VAE provides an analytical framework for quantifying disease-associated cellular deviations relative to healthy reference states. Applied to AD, this approach revealed distinct yet coordinated alterations across fibroblasts, endothelial cells, SMCs and immune cells, which informed the prioritization of candidate therapeutic. The framework may therefore be applicable to other diseases characterized by heterogeneous cellular alterations for which representative healthy reference tissues are available.

## Materials and Methods

### Ethical Approval

All human research was conducted in accordance with official ethical guidelines and approved by the Ethics Committee of the Zhong Shan Hospital of Fudan University (Approval NO: B2019-231R). The investigation conforms to the principles outlined in the Declaration of Helsinki. The patients provided their written informed consent before they participate in this study. The animal experiment has been approved by animal ethics committee of the Zhong Shan Hospital of Fudan University.

### Data sources

This study integrated scRNA-seq datasets from seven cohorts of human aortic tissue to systematically characterize cell-state deviations associated with AD (Table S9-S10). Primary case-control analysis was restricted to comparisons between AD and non-aneurysmal/healthy controls. Publicly available expression matrices were downloaded directly from the Gene Expression Omnibus (GEO) database under accession numbers GSE166676^39^, GSE189795^40^, GSE222318^7^, GSE226492^41^, GSE254132^8^ and GSE213740^42^. Donar identifiers, disease annotations and cell-type labels obtained from the corresponding studies. Cell-type annotations were available for GSE189795, GSE226492 and the combined GSE254132/GSE213740 datasets. Approximate counts were reconstructed for GSE189795 by inverse log-normalization using the reported cell-level library sizes^43^, while count data was available for all the other studies. Count matrices were directly available for the remaining public datasets.

An additional institutional dataset was generated from non-aneurysmal aortic tissue collected from three individuals at the Institute of Vascular Surgery, Zhongshan Hospital. Briefly, freshly collected aortic tissues were rinsed with prechilled phosphate-buffered saline (PBS), minced into small pieces, and enzymatically dissociated in Dulbecco’s modified Eagle medium (DMEM) containing 1 mg/mL collagenase I, 1 mg/mL hyaluronidase, and 20 U/mL DNase I at 37°C for 30–90 min. Cell suspensions were assessed for viability using trypan blue exclusion, and samples with >85% viable cells were subjected to scRNA-seq. Single-cell libraries were prepared using the Chromium Single Cell 3′ Reagent Kits v3.1 (10x Genomics) following the manufacturer’s instructions, with a target recovery of 10,000 cells per sample. Briefly, individual cells were encapsulated in gel bead-in-emulsions (GEMs), followed by reverse transcription, cDNA amplification, and library construction. Libraries were assessed using an Agilent 2100 Bioanalyzer and Qubit fluorometer and subsequently sequenced on an Illumina platform using paired-end 150-bp reads. After sequencing data processing and quality control, 54,158 cells were retained, with a mean of 18,052.7 cells per individual.

The final integrated dataset comprised 423,126 cells from 49 individuals, with a mean of 8,635.2 cells per individual. Among these, 210,185 cells from 26 individuals with AD with a mean of 8,084 cells per individual, whereas 212,941 cells were obtained from 23 control individuals, with a mean of 9,258.3 cells per individual.

### Embedding extraction and batch correction

A pretrained 80-million-parameter single-cell foundation model (CellFM) was used to extract cell-level transcriptomic representations^44^. Genes were mapped to HGNC-approved symbols using gene symbols and aliases. For cells with total counts > 100,000, counts were proportionally downscaled and rounded to the nearest integer. Up to 2,048 expressed genes were retained per cell. For cells with more than 2,048 genes, a subset was sampled without replacement, with sampling probabilities proportional to log(1 + count).

Expression values for the selected genes were then normalized to a total of 10,000 and log-transformed. Finally, 1,536-dimensional cell embeddings were obtained by mean pooling over non-padding gene-token representations.

Then potential batch effects across datasets were corrected using batchaif v0.0.4, a framework combining conditional variational autoencoding with adversarial learning^45^. Its conditional variational autoencoder and auxiliary-classifier modules were adapted to standardized CellFM embeddings. A projection constraint encouraged cosine similarity between reconstructions conditioned on the reference dataset and those conditioned on randomly selected alternative datasets, where GSE222318 was designated as the reference dataset. For each cell, the difference between decoder outputs conditioned on the reference and original datasets was added to the input embedding using the posterior mean, followed by inverse standardization.

### Two-stage hierarchical MoE-VAE healthy-reference model

A two-stage hierarchical MoE-VAE was constructed using the corrected embeddings as input. For cell embedding ***x***_*i*_, let expert *e* = (*m, k*) indexed subtype *k* within major cell type *m*. The joint responsibility from the two gates and the expert prior mass were

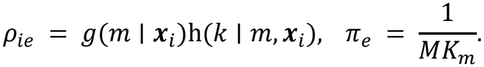

Here, *M* is the number of major cell types and *K*_*m*_ is the number of subtypes within type *m*. Both gating probabilities were obtained using softmax functions. While all the experts shared an encoder with two hidden layers of 512 and 256 units and a decoder with the reverse configuration, each expert was conditioned on a 128-dimensional expert embedding and incorporated a low-rank adapter at the decoder output to capture state-specific deviations from the shared representation. This design allowed individual experts to model distinct cellular substates while limiting unnecessary model complexity. All hidden layers used Gaussian error linear unit (GELU) activations, layer normalization and dropout of 0.1.

We assigned the 128-dimensional latent vector ***z*** a standard normal latent prior *p*(***z***). The encoder predicted the mean ***μ***_*ie*_ and the marginal variances ***v***_*ie*_ of the diagonal Gaussian variational posterior *q*_*ie*_. Conditioned on ***z*** and expert *e*, we modelled the embedding as multivariate normal distribution *p*_*θ*_(***x***_*i*_ ∣ ***z***, *e*) with mean ***f***_*θ,e*_(***z***) and from the decoder with parameters *θ* and covariance (*D/*2)***I***_*D*_ where *D*=1,536. Thus, the joint distribution of the embedding could be factorized as *p*_*θ*_(***x***_*i*_, ***z***, *e*) = *π*_*e*_*p*(***z***)*p*_*θ*_(***x***_*i*_ ∣ ***z***, *e*). Summing over experts and integrating over ***z*** gives the marginal likelihood of the observed embedding:

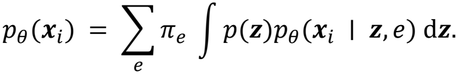

As the marginal likelihood was analytically intractable due to the nonlinear decoder, we derived a per-cell variational loss from the evidence lower bound (ELBO) and included it in both stage-specific training objectives.

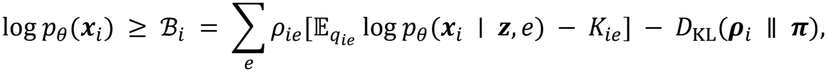

where it combines the expected reconstruction log likelihood across experts weighted by their gate probabilities, with Kullback-Leibler (KL) penalties that regularize the expert assignments and the latent posterior towards the corresponding priors. The latent KL *K*_*ie*_ could be expressed as follows.

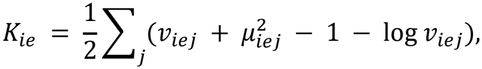

where *j* is the latent dimension index. The pre-cell loss was implemented as:

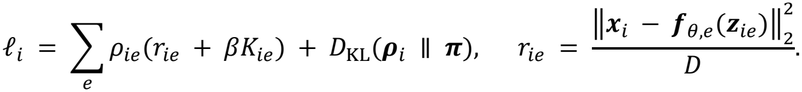

Here, *r*_*ie*_ averages the squared reconstruction errors across embedding dimensions when the decoder uses latent vector ***z***_*ie*_, and it equals the conditional negative log likelihood up to an additive constant when the observation variance is fixed.

In stage 1, the healthy-reference model was trained on control cells for 34 epochs. The expected reconstruction error was estimated using one reparametrized draw ***z***_*ie*_ per cell-expert pair, with the latent KL term weighted by *β*. When *β* = 1, the resulting per-cell loss provides a Monte Carlo estimate of the negative ELBO up to an additive constant. Semi-supervised training was initialized by fitting the major gating network to observed cell-type labels for two epochs. Unannotated cells were assigned pseudo-labels when the maximum predicted major-type probability was at least 0.70. Within each major type, cells with either observed labels or pseudo-labels were clustered using the Leiden algorithm^46^ on a Euclidean 15-nearest-neighbour grap. Up to ten clusters per major type were retained, with smaller clusters merged into the nearest retained cluster based on centroid distance. Another two epochs of regularized initialization of the subtype gates and experts were guided by Leiden assignments, with a subtype cross-entropy weight of 1.2 and *β* = 1. Joint training then proceeded for 30 epochs, with *β* linearly increased to 1 over the first 20 epochs and the shared expert layers frozen for the first three epochs. The joint objective was evaluated across all training cells

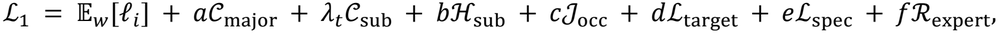

where a = 3, b = 5, c = 0.5, d = 1, e = 8 and f = 0.004, with *λ*_*t*_ was 0.6 for epochs *t* from 1 through 12 and 0 thereafter. Here, E_*w*_ denotes a weighted mean, with weights inversely proportional to participant-specific cell counts and normalized across eligible cells. Major-type cross-entropy *C*_major_ enforced agreement with observed and pseudo-labels, with the latter weighted at 0.2 relative to observed labels. Subtype cross-entropy *C*_sub_ reinforced the Leiden assignments. To encourage confident subtype assignments, *H*_sub_ averaged conditional entropy normalized by log *K*_*m*_ and weighted by major-type probabilities, while major types with a single subtype contributed zero. To discourage subtype collapse, *J*_occ_ averaged the Jensen-Shannon divergence between within-type responsibility proportions and add-one-smoothed Leiden cluster proportions across major types. The target loss *L*_target_ anchored each expert to its Leiden-assigned cells through reconstruction and latent KL penalties, and the specialization loss *L*_spec_ encouraged the target expert to reconstruct its assigned cells more accurately than competing experts within the same major type.

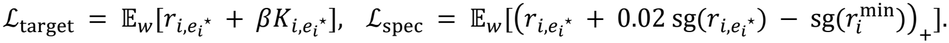

Here, 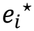 denotes the Leiden-assigned expert, 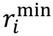 is the minimum reconstruction error among competing experts within the same major type; (·)_+_ denotes the positive part, and sg(·) denotes the stop-gradient operator. Cells without a competing expert were excluded from *L*_spec_. Gaussian shrinkage *R*_expert_ pregularized expert-specific embeddings and decoder adapter parameters using their mean squared values, summed within experts, averaged across experts and scaled by 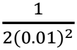.

Model selection was based on 3-fold participant-level cross-validation within the training controls to assess reconstruction, major-type annotation accuracy and subtype support. After checkpoint selection, subtypes were iteratively pruned using assignments from all control cells. A subtype was eligible for removal if it accounted for less than 5% of within-major responsibility mass or had fewer than two participants with at least 10 hard-assigned cells each. At least one subtype was retained per major type.

In stage 2, we froze the pruned stage 1 experts and refitted only the hierarchical gates on both AD and control cells. With *β* = 1, the reconstruction term in *l*_*i*_ was evaluated at the latent posterior mean as a deterministic surrogate for its expectation. The objective function was

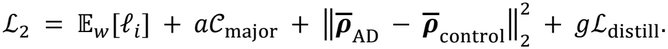

Where a = 3 and g = 4. Major-type cross entropy was restricted to observed labels and the alignment term penalized the squared distance between weighted mean joint responsibility vectors for AD and controls. To preserve control-cell assignments, the pruned stage 1 gate (*s* = 1) guided the stage 2 gate (*s* = 2) through distillation. Responsibilities 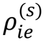 were floored at 10^−8^, temperature-scaled *T* = 5 and renormalized over retained experts:

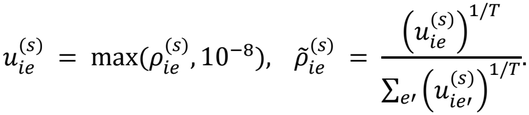

Distillation used the *T*^2^-scaled KL divergence from teacher to student, averaged over control cells *B*_0_ with inverse participant cell-count weights *w*_*i*_, expressed as

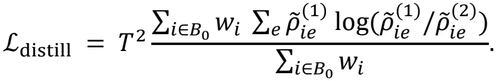

Both stages used AdamW with initial learning rate 3×10^−4^, weight decay 10^−5^ and gradient norm clipping at 5, with cosine annealing to 10^−6^ for joint and gate-only training. Stage 1 used 256-cell batches, and stage 2 accumulated 128-cell microbatches into condition-balanced batches of 512. Validation participants were randomly drawn from multiple study sources, with three controls held out in stage 1 and four additional AD participants in stage 2. Checkpoints were selected by validation loss from joint epoch 13 at stage 1 and epoch 5 at stage 2, with a minimum improvement of 10^−4^ and patience of 5 epochs, yielding joint epoch 26 and epoch 8 respectively.

### Quantification of AD-associated deviation from the healthy reference

With both groups mapped to the same healthy-reference experts, we calculated the mean squared reconstruction error *r*_*ie*_ for cell *i* and expert *e* by decoding the expert-specific latent posterior mean ***μ***_*ie*_. Each cell was assigned to the major type with highest posterior probability under the stage 2 gate. For an expert *e* in major type *m*, let ℐ_*sm*_ denote the cells assigned to major type *m* in condition *s*, with *s* = 1 for AD and *s* = 0 for controls and ℰ_*m*_ is the set of other experts within the same major, the relative deviation *R*_*e*_ was calculated as:

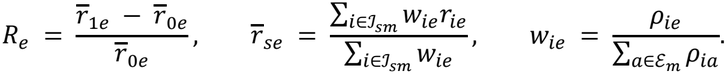

Cell-level reconstruction error was regressed on the disease status by weighted least squares using the same conditional subtype weights *w*_*ie*_. One-sided normal Wald test was applied for increased error in AD using participant-clustered sandwich covariance with finite-cluster correction.

The major-type score *R*_*m*_ averaged the subtype deviations using the within-major responsibility fractions *ω*_*e*∣*m*_, and the one-sided subtype *P* values *p*_*e*_ were also combined by weighted Stouffer aggregation using the same responsibility fractions. With *Ф* denoting the standard normal cumulative distribution function, the major-type statistic *Z*_*m*_ and its nominal upper-tail probability *p*_*m*_ were

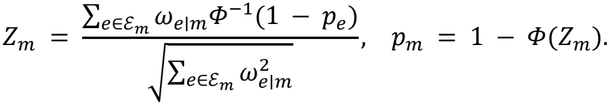

Benjamini-Hochberg False-Discovery Rate (BH-FDR) method was applied separately across subtypes and across major types for multiple testing.

### Healthy-reference subtype annotation and AD-associated differential expression analysis

To identify subtype-specific markers, each subtype was compared with the remaining subtypes within the same major cell type using hard-assigned subject-level pseudobulks from controls, accounting for within-participant correlations. Paired conditional Poisson models were applied incorporating library-size offsets, with two-sided normal Wald tests using the larger of model-based and subject-sandwich variance estimates. Comparisons required at least three paired subjects with ten cells per group. When support was insufficient, the threshold was sequentially relaxed to five cells per group, then one cell per group in two paired subjects. BH-FDR method was used for multiple testing across subtype-gene tests within each major type. In addition to corrected statistical significance, subtype-specific marker identification also required an absolute log2 fold change ≥ 0.25, direction concordance ≥ 60% and counts per million (CPM) > 1 in ≥ 5% of subtype pseudobulks.

AD-associated differential expression analysis was performed through edgeR^47^ using hard-assigned subject-subtype pseudobulks, with at least three subjects and 30 cells per condition. Genes were eligible for testing if they had total counts ≥ 5 and CPM > 1 in at least one subject or 10% of subjects. Counts were normalized by the trimmed mean of M-values (TMM) method. Negative-binomial quasi-likelihood models were constructed using robust dispersion estimation and two-sided F-tests. BH-FDR adjustment was applied within each subtype. For downstream interpretation, additional criteria included an absolute log2 fold change ≥ 0.25, CPM > 1 in ≥ 10% of subjects in either group and direction concordance ≥ 60% relative to opposite-group medians.

For gene prioritization, protein-coding genes meeting the above criteria and nominal *P* < 0.05 were assigned signed standard-normal scores derived from two-sided *P* values and log2 fold-change directions. Scores were combined using weighted Stouffer aggregation, first across subtypes within each major type and then across major types with positive deviation. Weights were derived by min-max scaling positive subtype deviations *R*_*e*_ within each major cell type and positive major-type deviations *R*_*m*_, with 0.05 added to each scaled value before normalization to sum to one. BH-FDR method was used for multiple-testing. Downstream lists required support from at least two subtypes within a major type or at least two major types globally.

### Functional enrichment and cell–cell communication analysis

Genes with a global adjusted *P* < 0.05 and differential-expression support in at least two major cell types were ranked by the absolute global weighted Stouffer *Z* score. Gene Ontology (GO) Biological Process enrichment was assessed with *gseGO* function from clusterProfiler 4.20.0 using human gene symbols (org.Hs.eg.db). The ranking was independent of the direction of differential expression.

AD and control cells were analysed separately with CellChat 2.1.2 using *CellChatDB*.*human*^48^. Cells assigned to the selected major cell types were retained if their maximum Stage 2 major-type probability was at least 0.5. Communication probabilities were estimated from log-normalized expression using 10% trimmed means, with population-size weighting disabled. Within-condition *P* values were estimated using 100 cell-label permutations. Cell-count and cross-participant consistency filters were applied with min.cells = 10 and min.samples = 5. Interactions with positive communication probabilities and *P* < 0.05 in either condition were eligible for the network. Only interactions between distinct major cell types were retained, and each required at least one differentially expressed ligand gene or subunit in the sender or receptor gene or subunit in the receiver with within-major adjusted *P*<0.05.

### Transcriptomic drug-reversal screening and drug-gene network analysis

For SMCs, ECs, fibroblasts and T/NK cells, AD signatures were restricted to genes with a within-major adjusted *P* < 0.05, support from at least two subtypes and mean subject-level direction concordance > 0.60. Up to 150 genes per direction were selected by absolute combined Stouffer *Z* score and queried against the SigCom LINCS l1000_cp library^49,50^. Reversal scores were averaged across signatures within each compound-cell line combination, then averaged equally across mapped cell lines (Table S11). Available major-type scores were combined by Stouffer aggregation weighted by the relative reconstruction deviation. Candidates were required to show reversal in at least one major cell type, have a positive global reversal *Z* score and have a PubChem compound identifier. Drug candidates were ranked using a composite score comprising four components: the number of reversing major cell types, global reversal strength, deviation-weighted reversal support and log1p-transformed mean LINCS Fisher evidence across reversing major cell types. Each component was normalized to its maximum across eligible candidates, with respective weights of 0.50, 0.40, 0.05 and 0.05.

Reconstruction-error reduction following in silico perturbation was quantified as 100 × (mean error before - mean error after)/mean error before. Positive values indicated reduced reconstruction error, whereas negative values indicated increased error. Responses were summarized at the expert and major cell-type levels

For the five highest-ranked compounds, human drug targets were retrieved through the DGIdb v5 GraphQL API. Up to 75 AD-associated genes per expression direction and major cell type were selected in ascending order of adjusted *P*. Drug targets were linked to these genes through directed regulatory relationships in the OmniPath or through functional associations in STRING v12.0 with a confidence score of at least 0.70.

### In-vivo validation

Three-week-old male C57BL/6J mice were randomly assigned to four groups: vehicle, PD-0325901, GSK-429286A or tanespimycin (*n* = 15 per group). AD was induced by administering 0.5% BAPN in drinking water for 28 days. The maximum diameter of the ascending aorta was measured by echocardiography. Elastic fibre damage was assessed on EVG-stained sections using a previously described four-grade scale^51^.

For scRNA-seq, aortic tissues were collected from 12 mice (*n* = 3 per group) across the four experimental groups. Briefly, tissues were rinsed with prechilled PBS, minced into small pieces, and enzymatically dissociated in DMEM containing 1 mg/mL collagenase I, 1 mg/mL hyaluronidase, and 20 U/mL DNase I at 37°C for 30-90 min. After dissociation, single-cell suspensions were filtered, and cell viability was assessed using trypan blue staining. Cells from individual mice were labeled with sample-specific hashtag oligonucleotide (HTO) antibodies and pooled for multiplexed scRNA-seq. Gene-expression and HTO libraries were prepared using the Chromium Single Cell 3^′^ platform according to the manufacturer’s instructions. Briefly, cells were encapsulated into gel bead-in-emulsions, followed by reverse transcription, cDNA amplification, and library construction. Library quality and concentration were assessed using an Agilent 2100 Bioanalyzer and a Qubit fluorometer. The resulting libraries were sequenced on an Illumina platform using paired-end 150-bp reads.

HTO counts were obtained from Cell Ranger 8.0.1 feature-barcode matrices. Cells with at least 200 detected genes and 500 unique molecular identifiers (UMIs), at most 20% mitochondrial UMIs and a singlet call from per-library Scrublet in Scanpy 1.11.5 were used for the following analysis. HTO assignments were initialized using deMULTIplex2 1.0.2, with negative and multiplet calls refined using scDemultiplex 0.1.2 in Seurat 5.5.1. For each cell-tag pair, scDemultiplex calculated a compatibility score as the smaller of the fitted beta-binomial cumulative probability at the observed HTO count and its complement. Scores were BH-adjusted across cells for each tag within each library. Cells with nonzero HTO counts and exactly one compatible tag were assigned mouse identities based on library and tag, resulting in 30,030 cells for 12 mice.

A total of 37,795 cells comprising both HTO singlets and HTO multiplets were used for cell type annotation. The reference comprised 11,412 cells with author-provided annotations from the GSE174384 chow-fed aorta and Tabula Muris Senis spleen datasets. Using scvi-tools 1.3.3, scVI and scANVI were trained sequentially for 100 and 50 epochs, respectively, on 2,124 genes. Both models used two 128-unit hidden layers, a 20-dimensional latent space and a negative-binomial likelihood with gene-by-batch dispersion. Query cells were included as unlabeled observations, with reference dataset defining the batch. Cell-type labels were assigned by inverse-squared-distance voting among the 250 nearest reference cells in latent space using scikit-learn 1.7.2.

For each drug-cell-type pair, we selected significant human AD-associated genes belonging to drug-related GO sets and mapping to expressed mouse orthologues. The GO sets comprised GO:0070371 for PD-0325901, GO:0030036 and GO:0007266 for GSK-429286A, and GO:0006457, GO:0051082, GO:0006986 and GO:0042026 for tanespimycin. GOALL annotations were obtained using AnnotationDbi 1.74.0 and org.Hs.eg.db 3.23.1, with GO terms defined by GO.db 3.23.1. For gene set within each pair, signed human Z statistics were negated and normalized by the sum of their absolute values to derive gene weights. Mouse-cell counts were normalized to 10,000 UMIs per cell and log1p-transformed, and set scores were calculated as weighted sums across genes. Higher scores indicated expression patterns opposing the human AD-associated program. Drug-vehicle differences in cell scores were assessed across seven drug-cell-type contrasts using one-sided Welch’s t-test, with BH-FDR for multiple correction. To assess the robustness of score differences to individual treated mouse groups, a leave-one-group-out sensitivity analysis was performed by sequentially excluding each treated mouse group while retaining all vehicle cells.

## Data Availability

All data produced in the present study are available upon reasonable request to the authors.

## Data availability

Publicly available single-cell sequencing datasets used in this study can be accessed through the Gene Expression Omnibus (GEO) database. Requests for access to the institutional data used in this study should be directed to Prof. Wang.

## Code availability

Primary analyses were performed using Python 3.10.20. Expression matrices were processed with Scanpy 1.11.5 and AnnData 0.11.4. CellFM inference, batch correction and MoE-VAE fitting were performed using PyTorch 2.5.1 (CUDA 12.1). MindSpore 2.9.0 was used to read the original CellFM checkpoint, and CVAE and auxiliary classifier from batchaif 0.0.4 was used for batch correction. Subtype initialization was perfirmed using leidenalg 0.12.0. Most regression and statistical tests were conducted using statsmodels 0.14.6 and SciPy 1.15.2. Pseudobulk differential expression, GO enrichment and cell-cell communication analyses were performed using edgeR 4.10.1, clusterProfiler 4.20.0 and CellChat 2.1.2 respectively in R 4.6.0.

## Author contributions

Genmao Cao conceived the original research idea, provided the single-cell RNA-sequencing data, led the in vivo validation, performed and analyzed the experiments, conducted additional computational analyses, prepared data visualizations and drafted the manuscript. Runye Shi conceived and developed the hierarchical generative model, designed the computational methodology, performed the majority of computational analyses, prepared data visualizations, revised the manuscript and supervised the project. Hanji Fang, Zhiqin Chen, Yubin Hu and Weiguo Fu assisted with the in vivo experiments and data interpretation. Xiaolei Lin and Jianfeng Feng participated in discussions of the analyses. Lixin Wang secured funding and supervised the overall project.

## Acknowledgements

We would like to acknowledge the patients who took the time to participate in this study. This work received support from the following sources: National Science Foundation of China (grant number: 82270415, T2288101, 82304241), Fujian Provincial Science and Technology Plan Project-Fujian Provincial Natural Science Foundation Project (grant number: 2022D013), Fujian Province Health and Wellness Science and Technology Program (grant number: 2021GGB030).

